# A cortical signature of hypertensive pregnancy in the infant brain

**DOI:** 10.64898/2026.12.13.26370370

**Authors:** Eugenia Giampetruzzi, Gracie J. Grimsrud, Jean R. Bahk, Chase Antonacci, Brooke L. Sevchik, Steven L. Meisler, Jocelyn A. Ricard, Louise G. Lima, Vanessa Garlepp, Todd Coleman, Ivanka Maric, Gary M. Shaw, Russell A. Poldrack, Ian H. Gotlib

## Abstract

Children born following hypertensive pregnancies have elevated rates of neuropsychiatric difficulties. Yet how and when these risks first become evident in the infant brain is unclear. Hypertensive pregnancy frequently necessitates earlier delivery, shifting a critical period of brain development from the intrauterine to the extrauterine environment. Existing neuroimaging studies are limited to small samples of very-preterm infants and single imaging modalities, so the consequences of hypertensive pregnancy and the earlier delivery it often requires for the infant brain remain unknown. Here we analyzed multimodal MRI data from a national U.S. cohort of 1,620 infants, born across the full range of gestational ages and scanned at similar postmenstrual ages. Infants born following hypertensive pregnancies had greater cortical thickness across more than one-third of cortical parcels, concentrated in motor, attention, and frontal regions. This difference was robust to adjustment for extensive demographic, clinical, and imaging-related factors. In contrast, white-matter microstructure and functional-network organization did not differ consistently. Earlier delivery was associated with greater cortical thickness and accounted for part, but not all, of this difference. These findings reveal a selective cortical signature of hypertensive pregnancy in the infant brain, providing a target for understanding its association with later neurodevelopmental and psychiatric outcomes.

## Introduction

Hypertensive disorders of pregnancy (HDP), including gestational hypertension and preeclampsia, complicate approximately one in seven delivery hospitalizations and are a leading cause of pregnancy-related death in the United States.^1^ Beyond these acute risks to maternal health, HDP has been associated with adverse neurodevelopmental and behavioral outcomes in offspring from childhood through early adulthood, including delayed motor, cognitive, and language development,^2–4^ and increased risk of severe psychiatric disorders such as schizophrenia.^5^ Neuroimaging studies of children and adolescents provide evidence that these outcomes are accompanied by differences in brain structure. For example, maternal hypertension has been associated with greater cortical thickness during late childhood^6^ and lower white-matter fiber volume and fractional anisotropy during adolescence.^7^ Together, these findings indicate that HDP may have lasting consequences for multiple domains of offspring neurodevelopment.

It is important to note, however, that all of these studies assess offspring years after birth, when neurodevelopmental outcomes reflect not only prenatal exposures but also years of postnatal experience. Early infancy is a period of rapid and experience-sensitive brain development, during which synaptogenesis, myelination, and refinement of neural circuits establish the foundation for later development.^8–10^ In particular, white-matter microstructure, cortical morphology, and functional-network organization develop rapidly during the first postnatal months.^11–13^ Moreover, brain development during infancy is linked to neurodevelopmental and psychiatric outcomes years later.^14–17^ Therefore, brain differences that are present shortly after birth may mark the starting point of developmental trajectories that link HDP to later neurodevelopmental and psychiatric outcomes. Multimodal neuroimaging in early infancy can determine whether, and in which domains, such differences in brain development are already present in infants born following HDP, before substantial postnatal experience has accumulated. Large population-based cohorts with infant MRI, such as the HEALthy Brain and Child Development (HBCD) Study, now make it possible to address these questions at scale.^18^

To date, however, neuroimaging studies of infants born following HDP have been limited to relatively small samples of infants recruited from neonatal intensive care unit (NICU) settings^21^ or born very preterm (i.e., before 32 weeks of gestation).^19,22^ In 395 infants born at or before 32 weeks, Jain et al.^19^ found that HDP was associated with higher radiologist-rated brain abnormality scores on MRI acquired between 39 and 44 weeks postmenstrual age (PMA; gestational age at birth plus postnatal age), driven primarily by scores of white-matter abnormality. Follow-up of the same cohort found lower cognitive and language scores at 2 years of age in infants born following HDP, with the early brain abnormality scores accounting for part of this association with cognitive development.^22^ Similarly, Xing et al.^20^ found that fractional anisotropy in several white-matter regions increased with PMA in preterm controls but not in preterm infants exposed to preeclampsia, suggesting slower white-matter maturation following hypertensive pregnancy. In contrast, Ushida et al.^21^ found no differences in brain volumes following HDP in 94 preterm infants, only 20 of whom were born following HDP. Thus, these studies provide mixed evidence of differences in infant brain development following HDP. Each study was relatively small and assessed radiologist-rated brain abnormality scores, and narrowly selected white-matter regions or brain volumes; none characterized white-matter microstructure, cortical morphology, and functional-network organization within the same cohort, and all were restricted to infants born preterm.

This focus on infants born preterm is understandable given that HDP increases the likelihood of preterm birth^23^ and, in more severe cases, frequently necessitates medically indicated preterm delivery to protect maternal and fetal health.^24,25^ Importantly, however, HDP can shorten gestation even in milder cases, prompting planned delivery between 37 and 39 weeks, which is outside the conventional definition of preterm birth.^24,25^ Prior studies, which have not included infants born outside the preterm range, cannot establish whether their findings are specific to high-risk preterm clinical samples or extend more generally to infants born following HDP. Moreover, these studies have not treated gestational age at birth as a continuous variable. Therefore, it is not clear whether infant brain differences following HDP reflect hypertensive pregnancy itself, the earlier delivery it often requires, or both.

Understanding how earlier delivery following HDP contributes to differences in infant brain development is important given that gestational age at birth *itself* has been associated with differences in infant brain structure and function. Indeed, comparisons conducted at the same PMA at scan indicate that infants born before 32 weeks of gestation who spend part of the third trimester outside the uterus exhibit slower growth of the cerebrum, cerebellum, and brainstem than fetuses who remain in utero during the same developmental period.^26^ Lower gestational age at birth has also been related to less mature white-matter microstructure, including lower fractional anisotropy and higher diffusivity across major white-matter tracts.^27,28^ Differences in cortical structure are likewise evident during infancy. Infants born very preterm and scanned at approximately 40 weeks PMA have greater cortical thickness across several frontal, parietal, and insular regions.^29^ Longitudinal findings further suggest that preterm birth alters the trajectory of cortical thickness changes across development.^30^ Preterm birth has also been associated with shallower sulci^31^ and with less segregated functional-network organization measured near 40 weeks PMA.^32^ Collectively, these findings indicate that brain differences associated with lower gestational age at birth are already present in infancy and provide important developmental context for differences observed later in childhood and adolescence.

Notably, variation in early brain development related to gestational age at birth is not confined to infants born preterm. A growing literature indicates that brain development early in life varies continuously with gestational age at birth rather than differing simply between infants born preterm and those born at full term.^33^ At the same PMA, infants with lower gestational age at birth have spent more time developing outside the uterus. Comparing infants at the same PMA is therefore important, as models based on postnatal age can conflate gestational age at birth with general postnatal maturation.^34^ Thus, determining the extent to which associations between HDP and infant brain measures are accounted for by earlier delivery requires modeling gestational age at birth continuously across the full range without assuming a linear association with brain development.

In the present study, we leveraged data from 1,620 infants in the HBCD Study to examine associations between HDP and infant brain development across white-matter microstructure, cortical morphology, and functional-network organization. We first tested whether infants born following HDP and normotensive pregnancies differed across the three imaging modalities and characterized the spatial distribution of any observed differences. As infants were born across a wide range of gestational ages but scanned within a narrow PMA window, we then modeled gestational age at birth continuously, without assuming linearity, to determine the extent to which earlier delivery accounted for the observed differences. We hypothesized that HDP would be associated with differences in infant brain development and that earlier delivery would account for part of these differences.

## Results

## Sample

### Study design

Data were obtained from Release 2.1 of the HBCD Study, a longitudinal study of early brain and child development in which assessments began during pregnancy and will continue through early childhood.^18^ As outlined in Figure 1, the present study used maternal self-report questionnaire data and infant MRI data collected during the first two visits. Visit 1 occurred during pregnancy at a median gestational age of 27 weeks (IQR, 22-32); 85% of visits occurred at or after 20 weeks. At this visit, mothers completed questionnaires assessing their history of hypertension and other physical health conditions. Visit 2 occurred at a median of 4.7 weeks postpartum (IQR, 3.5-6.3). At Visit 2, mothers retrospectively reported HDP and co-occurring pregnancy complications, and infants underwent MRI; 95% of infants were scanned by a postnatal age of 9 weeks. HBCD scheduled infant MRI by PMA, so infants were scanned at a median PMA of 43.4 weeks (IQR, 42.4-44.4).

**Figure 1.**
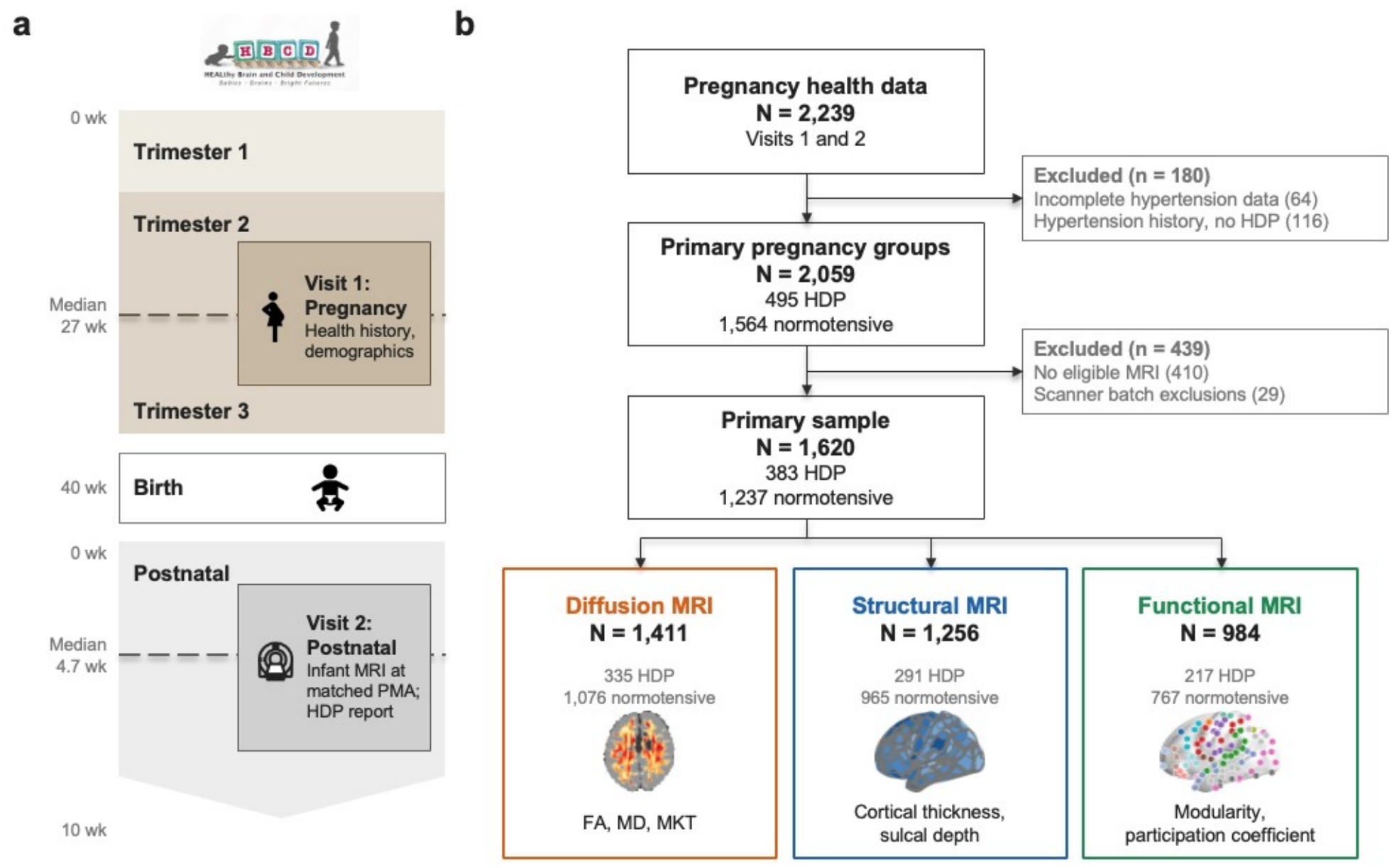
Study timeline and analytic samples. *Note.* (a) Timing of study visits. (b) Derivation of the analytic sample and the MRI modalities and global measures examined, with a representative image of each modality. Modality-specific samples overlap and do not sum to the total sample. PMA = postmenstrual age; HDP = hypertensive disorders of pregnancy.

### Sample selection

Among 2,239 mothers who completed the health questionnaires at Visits 1 and 2, 64 were excluded because hypertension data were incomplete at one or both visits, precluding exposure classification. An additional 116 mothers who reported a history of hypertension at Visit 1 but did not report HDP at Visit 2 were excluded because the timing of their hypertension relative to pregnancy could not be established. Among the remaining 2,059 mothers with complete hypertension data, 495 reported HDP and 1,564 were normotensive. All participants were eligible for the primary analyses regardless of co-occurring pregnancy complications.

Of these dyads, 1,649 contributed eligible data from at least one MRI modality. After excluding 29 infants whose scans could not be harmonized across scanners (see Methods), the remaining 1,620 dyads comprised the primary study sample. Of the 1,620 infants, 383 were born following gestational hypertension, preeclampsia, or eclampsia (HDP group), and 1,237 were born to mothers who reported neither a history of hypertension nor a pregnancy-associated hypertensive event (normotensive group). We examined seven global infant brain measures across three MRI modalities (Figure 1b): mean diffusivity, fractional anisotropy, and mean kurtosis tensor, indexing white-matter microstructure (diffusion MRI); cortical thickness and absolute sulcal depth, indexing cortical morphology (structural MRI); and network modularity and mean participation coefficient, indexing functional-network organization (resting-state functional MRI). Samples were determined separately for each modality, so primary analyses included overlapping but non-identical samples for diffusion MRI (n = 1,411; 335 HDP and 1,076 normotensive), structural MRI (n = 1,256; 291 HDP and 965 normotensive), and functional MRI (n = 984; 217 HDP and 767 normotensive).

#### Sample characteristics

Sample characteristics for the 1,620 infants who contributed data from at least one MRI modality are presented in Table 1. Compared with mothers of infants in the normotensive group, mothers of infants in the HDP group had lower education and household income and were more often non-Hispanic Black but did not differ in age. Co-occurring pregnancy complications were reported by 32.4% of mothers in the HDP group and 18.0% of mothers in the normotensive group.

**Table 1.** Sample characteristics of the HDP and normotensive groups.

| **Characteristic** | **HDP<br>(n = 383)** | **Normotensive<br>(n = 1237)** | **SMD** |
|---|---|---|---|
| **Participant and pregnancy characteristics** |  |  |  |
| Maternal age, years | 32.0 (6.1) | 31.7 (5.5) | +0.05 |
| Maternal education, n (%) |  |  |  |
| High school or equivalent or lower | 109 (28.5) | 265 (21.5) | +0.16 |
| Some college or associate degree | 94 (24.6) | 268 (21.8) | +0.07 |
| Bachelor's degree | 82 (21.5) | 283 (23.0) | −0.04 |
| Graduate or professional degree | 97 (25.4) | 416 (33.8) | −0.18 |
| Total household income, n (%) |  |  |  |
| Less than \$10,000 | 56 (15.4) | 126 (10.7) | +0.14 |
| \$10,000 to \$24,999 | 55 (15.2) | 124 (10.5) | +0.14 |
| \$25,000 to \$49,999 | 48 (13.2) | 125 (10.6) | +0.08 |
| \$50,000 to \$74,999 | 29 (8.0) | 124 (10.5) | −0.09 |
| \$75,000 to \$99,999 | 30 (8.3) | 141 (11.9) | −0.12 |
| \$100,000 to \$199,999 | 102 (28.1) | 339 (28.7) | −0.01 |
| \$200,000 or more | 43 (11.8) | 203 (17.2) | −0.15 |
| Maternal race and ethnicity, n (%) |  |  |  |
| Non-Hispanic White | 182 (47.5) | 641 (51.8) | −0.09 |
| Non-Hispanic Black | 94 (24.5) | 222 (17.9) | +0.16 |
| Hispanic or Latino | 37 (9.7) | 160 (12.9) | −0.10 |
| More than one option selected | 53 (13.8) | 139 (11.2) | +0.08 |
| Non-Hispanic Asian | 17 (4.4) | 75 (6.1) | −0.07 |
| Gestational age at birth, weeks | 37.5 (2.2) | 38.8 (1.5) | −0.72 |
| Preterm birth (< 37 weeks), n (%) | 77 (20.1) | 58 (4.7) | +0.48 |
| Labor onset, n (%) |  |  |  |
| Spontaneous | 61 (16.0) | 550 (45.4) | −0.67 |
| Induced | 261 (68.3) | 534 (44.1) | +0.50 |
| No labor | 60 (15.7) | 128 (10.6) | +0.15 |
| Cesarean delivery, n (%) | 173 (45.2) | 391 (32.0) | +0.27 |
| Infant male sex, n (%) | 212 (55.4) | 642 (51.9) | +0.07 |
| Postnatal age at scan, weeks | 6.0 (2.8) | 4.8 (2.0) | +0.52 |
| Postmenstrual age at scan, weeks | 43.5 (2.1) | 43.6 (1.8) | −0.03 |
| Recruitment sites contributing, n | 26 | 26 | − |
| Dyads per site, median (range) | 58 (11 to 112) |  | − |
| **Hypertension characteristics** |  |  |  |
| Gestational hypertension, n (%) | 296 (77.3) | 0 (0.0) | − |
| Preeclampsia or eclampsia, n (%) | 177 (46.2) | 0 (0.0) | − |
| General history of hypertension, n (%) | 146 (38.1) | 0 (0.0) | − |
| Any co-occurring pregnancy complication, n (%) | 124 (32.4) | 223 (18.0) | +0.34 |
| **Imaging characteristics** |  |  |  |
| *Diffusion MRI (n = 1411)* |  |  |  |
| Global mean diffusivity, ×10<sup>−3</sup> mm<sup>2</sup>/s | 1.34 (0.08) | 1.33 (0.07) | +0.18 |
| Global fractional anisotropy | 0.190 (0.029) | 0.192 (0.029) | −0.07 |
| Global mean kurtosis tensor | 0.295 (0.043) | 0.295 (0.040) | +0.01 |
| Neighboring-DWI correlation | 0.835 (0.041) | 0.837 (0.040) | −0.05 |
| *Structural MRI (n = 1256)* |  |  |  |
| Global cortical thickness, mm | 1.257 (0.062) | 1.241 (0.064) | +0.25 |
| Global absolute sulcal depth, mm | 3.674 (0.123) | 3.662 (0.126) | +0.10 |
| BrainSwipes quality score | 0.913 (0.124) | 0.889 (0.146) | +0.17 |
| *Resting-state functional MRI (n = 984)* |  |  |  |
| Network modularity | 0.120 (0.034) | 0.122 (0.033) | −0.05 |
| Mean participation coefficient | 0.884 (0.012) | 0.884 (0.011) | +0.00 |
| Mean network connectivity | 0.0092 (0.0051) | 0.0089 (0.0058) | +0.07 |
| Mean framewise displacement, mm | 0.107 (0.027) | 0.106 (0.029) | +0.06 |
| Retained low-motion data, minutes | 11.5 (2.9) | 11.5 (2.8) | +0.00 |

*Note.* Values are M (SD) or n (%). Percentages exclude missing data. The sample includes all dyads contributing at least one MRI modality, and imaging characteristics are reported within each modality's analytic sample. Postnatal age at scan is the time elapsed between birth and MRI; postmenstrual age at scan is gestational age at birth plus postnatal age at scan. Education was missing for 6 dyads and household income for 76. Dashes indicate characteristics that define group membership. Values are unadjusted. HDP = hypertensive disorders of pregnancy; SMD = standardized mean difference.

Correlations among core study variables are presented in Table 2. As expected, infants in the HDP group were born earlier than were infants in the normotensive group (Figure 2a). HBCD scheduled infant MRI by PMA, so infants in the HDP group were scanned at an older postnatal age (Figure 2b) but at nearly the same PMA as infants of normotensive mothers (Figure 2c). Consistent with this design, HDP was associated with lower gestational age at birth but not with PMA at scan, and PMA at scan was correlated with most infant brain measures. Preterm birth was more common in the HDP group, but most of the group difference in delivery timing occurred outside the preterm range. Nearly half of infants in the HDP group were born at 37-38 weeks, compared with about a quarter of infants of normotensive mothers, and fewer infants in the HDP group were born at 39 weeks or later (Figure 2d). Labor was induced in 68.3% of mothers in the HDP group and 44.1% of mothers in the normotensive group, and 45.2% and 32.0%, respectively, had a cesarean delivery (Figure 2e, f).

**Figure 2.**
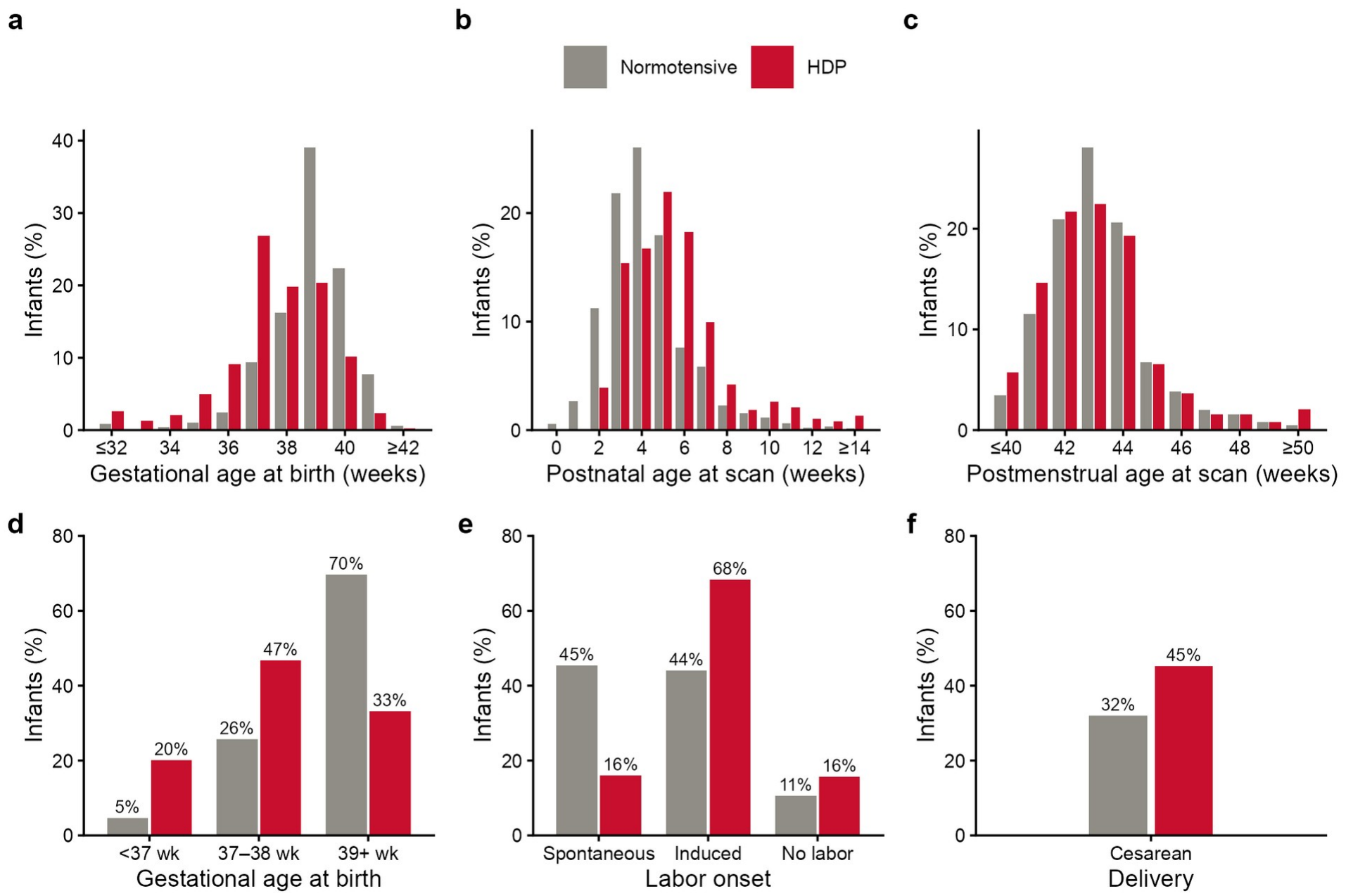
Infants born following HDP were delivered earlier and more often after induced labor but were scanned at similar postmenstrual ages. *Note.* Distributions of (a) gestational age at birth, (b) postnatal age at scan, and (c) postmenstrual age at scan, and percentages of infants by (d) gestational age at birth (preterm, before 37 weeks; early term, 37-38 weeks; and 39 weeks or later), (e) labor onset, and (f) cesarean delivery, in the HDP (red) and normotensive (gray) groups. Bars show the percentage of infants within each group. In panels a-c, the lowest and highest bins include all infants at or beyond those values. Postmenstrual age is gestational age at birth plus postnatal age. HDP = hypertensive disorders of pregnancy.

**Table 2.** Correlations among core study variables.

| **Variable** | **1** | **2** | **3** | **4** | **5** | **6** | **7** | **8** | **9** | **10** | **11** |
|---|---|---|---|---|---|---|---|---|---|---|---|
| 1. Hypertensive disorders of pregnancy | — |  |  |  |  |  |  |  |  |  |  |
| 2. Gestational age at birth | −.32* | — |  |  |  |  |  |  |  |  |  |
| 3. Postmenstrual age at scan | −.01 | .20* | — |  |  |  |  |  |  |  |  |
| 4. Mean diffusivity | .08* | −.20* | −.53* | — |  |  |  |  |  |  |  |
| 5. Fractional anisotropy | −.03 | .05 | .48* | −.41* | — |  |  |  |  |  |  |
| 6. Mean kurtosis tensor | −.01 | −.08* | .23* | .03 | .14* | — |  |  |  |  |  |
| 7. Cortical thickness | .12* | −.15* | .00 | .28* | −.14* | .02 | — |  |  |  |  |
| 8. Absolute sulcal depth | .04 | .03 | .65* | −.34* | .39* | .16* | .02 | — |  |  |  |
| 9. Network modularity | .01 | .08* | .29* | −.25* | .22* | −.01 | −.07* | .28* | — |  |  |
| 10. Mean participation coefficient | −.02 | −.07 | −.33* | .28* | −.26* | −.01 | .08* | −.31* | −.95* | — |  |
| 11. Any other pregnancy complication | .15* | −.15* | −.03 | .02 | −.04 | −.05 | .05 | −.05 | −.04 | .05 | — |

*Note.* Values are Pearson correlations. Coefficients involving the two binary variables are point-biserial or phi correlations. Correlations were computed pairwise, so n ranges from 814 to 1,620. Postmenstrual age at scan is gestational age at birth plus postnatal age. Imaging measures were harmonized across scanners using CovBat-GAM. \*q < .05 after Benjamini-Hochberg false discovery rate (FDR) correction across all 55 correlations.

### Primary analyses

*Infants born following HDP had greater cortical thickness.* We first compared infants in the HDP and normotensive groups on each of the seven global infant brain measures, using generalized additive models that adjusted for infant sex, PMA at scan, and image quality after harmonizing imaging measures across scanners. Infants in the HDP group had significantly greater cortical thickness than did infants in the normotensive group. Mean diffusivity was slightly higher in the HDP group, but this difference did not remain significant after FDR correction. There were no group differences in fractional anisotropy, mean kurtosis tensor, absolute sulcal depth, network modularity, or mean participation coefficient. Thus, across diffusion MRI, structural MRI, and resting-state functional MRI, cortical thickness was the only measure for which the group difference remained significant after FDR correction (Table 3). Minimum detectable effects at 80% power ranged from 0.13 to 0.19 SD across the seven measures. The difference in cortical thickness was well above this threshold, and the absence of significant differences in the other measures suggests that differences of this size or larger in those measures were unlikely. A bootstrap that re-estimated scanner harmonization in every resample yielded a 95% CI for the cortical-thickness difference nearly identical to the model-based interval of [0.20, 0.45].

**Table 3.** Associations of hypertensive disorders of pregnancy with global infant brain measures.

|  |  | **Primary model** |  |  | **Accounting for gestational age at birth** |  |  |
| **Measure** | **n (HDP/normotensive)** | **β [95% CI]** | ***p*** | ***q*** | **β [95% CI]** | ***p*** | ***q*** |
|---|---|---|---|---|---|---|---|
| *Diffusion MRI* |  |  |  |  |  |  |  |
| Mean diffusivity | 1,411 (335/1,076) | +0.14 [+0.03, +0.25] | .02 | .054 | +0.08 [−0.04, +0.19] | .19 | .33 |
| Fractional anisotropy | 1,411 (335/1,076) | −0.05 [−0.16, +0.06] | .39 | .54 | −0.09 [−0.21, +0.03] | .16 | .33 |
| Mean kurtosis tensor | 1,411 (335/1,076) | −0.03 [−0.15, +0.09] | .63 | .63 | −0.11 [−0.24, +0.01] | .07 | .25 |
| *Structural MRI* |  |  |  |  |  |  |  |
| Cortical thickness | 1,256 (291/965) | +0.32 [+0.20, +0.45] | <.001 | <.001 | +0.18 [+0.06, +0.31] | .004 | .03 |
| Absolute sulcal depth | 1,256 (291/965) | +0.09 [−0.00, +0.18] | .06 | .14 | +0.01 [−0.09, +0.11] | .90 | .90 |
| *Resting-state functional MRI* |  |  |  |  |  |  |  |
| Network modularity | 984 (217/767) | +0.04 [−0.09, +0.17] | .54 | .63 | +0.05 [−0.09, +0.19] | .47 | .55 |
| Mean participation coefficient | 984 (217/767) | −0.06 [−0.19, +0.07] | .38 | .54 | −0.06 [−0.20, +0.08] | .40 | .55 |

*Note.* β values are standardized differences between the HDP and normotensive groups; positive values indicate higher values in the HDP group. Imaging measures were harmonized across scanners (scanner × software version) with CovBat-GAM. Primary models adjusted for infant sex, image quality, and a smooth function of postmenstrual age at scan; models accounting for gestational age at birth additionally included a smooth function of gestational age at birth. Confidence intervals and p values use heteroskedasticity-robust standard errors. q values are Benjamini-Hochberg FDR-adjusted across the seven measures within each model. HDP = hypertensive disorders of pregnancy.

#### Earlier delivery accounted for part, but not all, of the group difference in cortical thickness

Infants in the HDP group were born earlier than infants in the normotensive group; therefore, we tested in three steps whether earlier delivery accounted for greater cortical thickness in the HDP group. First, across all infants regardless of group and adjusting for PMA at scan, lower gestational age at birth was associated with greater cortical thickness, greater absolute sulcal depth, higher mean diffusivity and mean kurtosis tensor, and a nonlinear association with fractional anisotropy (all q ≤ .002), but not with functional-network organization (Figure 3a, b, d-f). For cortical thickness, this association extended beyond the preterm range: infants born at 37-38 weeks had greater cortical thickness than did those born at 39 weeks or later (β = 0.28, 95% CI [0.16, 0.41]). This association was similar in the HDP and normotensive groups (interaction p = .36), but the HDP group had greater cortical thickness across a range of gestational ages at birth (Figure 3a). Second, adding gestational age at birth to the model comparing the HDP and normotensive groups attenuated the group difference in cortical thickness, but it remained significant (Table 3; Figure 3c). Gestational age at birth accounted for 0.14 SD (bootstrap 95% CI [0.10, 0.20]), or 43% (95% CI [27%, 77%]), of the 0.32 SD group difference. Third, we repeated the comparison with infants born at 39 weeks or later (N= 779; 94 HDP and 685 normotensive). The HDP group again had greater cortical thickness (β = 0.19, 95% CI [0.02, 0.37]; Figure 3c). Thus, even at the same gestational age, infants in the HDP group had greater cortical thickness than did infants in the normotensive group.

**Figure 3.**
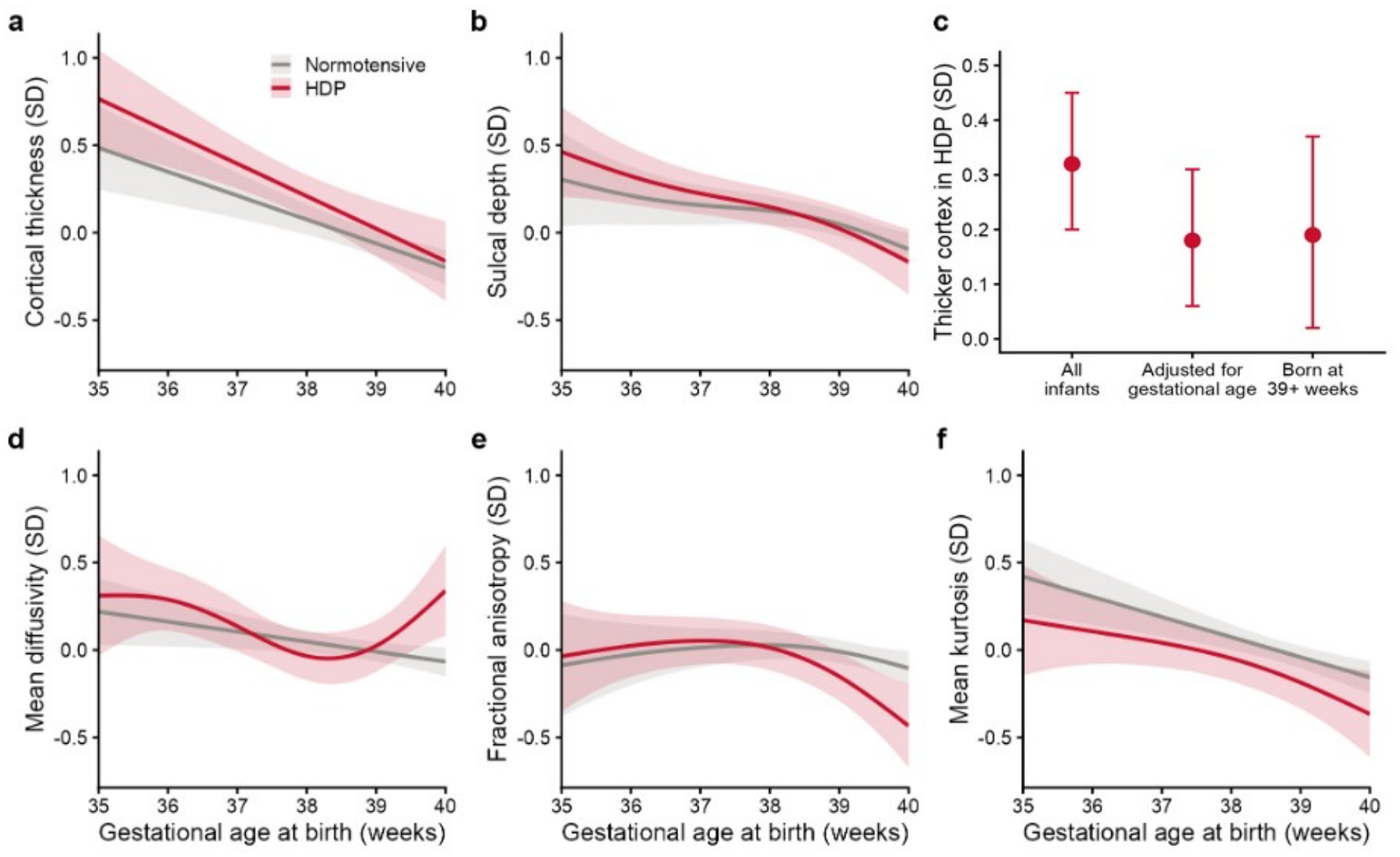
Gestational age at birth, infant brain measures, and the difference in cortical thickness following HDP. *Note.* Note. (a, b, d-f) Predicted brain measures across gestational age at birth in the HDP (red) and normotensive (gray) groups at the same postmenstrual age. Shaded bands are 95% confidence intervals. Curves are shown for 35-40 weeks, where both groups were well represented. (c) The cortical-thickness difference between groups among all infants, after adjustment for gestational age at birth, and among infants born at 39 weeks or later. Error bars are 95% confidence intervals. Gestational age at birth accounted for 0.14 SD (bootstrap 95% CI [0.10, 0.20]) of the total difference. Values are in standard deviation units. HDP = hypertensive disorders of pregnancy.

### Secondary analyses

#### Greater cortical thickness following HDP was not accounted for by sociodemographic, perinatal, maternal health, or imaging-related factors

The group difference was similar after adjustment for maternal age, race and ethnicity, education, and household income (Table 4). It was also similar after adjustment for co-occurring pregnancy complications, birth weight for gestational age, fetal growth restriction, NICU admission, and labor onset, and after excluding infants whose mothers reported co-occurring complications, infants admitted to the NICU or with fetal growth restriction, and multiple births. The difference was present among infants born after spontaneous labor, after induced labor, and without labor. The difference also remained after adjustment for prenatal substance use (nicotine, alcohol, cannabis, and opioids), pre-pregnancy body mass index, parity, diabetes, or low-dose aspirin use, and after excluding infants of mothers who reported any prenatal substance use. The estimate was larger after adjustment for low-dose aspirin use, which was reported only at Visit 1 and was therefore available for fewer than half of infants. It was similar after adjustment for total brain volume, across approaches to accounting for scanner, site, and image quality, and when each scanner was omitted in turn. Excluding infants born preterm attenuated the difference, as did adjusting for all covariates in a single model, but the difference remained significant in both analyses. The difference did not vary by infant sex, labor onset, or scanner.

**Table 4.** Sensitivity analyses of the cortical-thickness difference.

| **Analysis** | **n (HDP)** | **β [95% CI]** | ***p*** |
|---|---|---|---|
| *Primary model* |  |  |  |
| HDP vs normotensive, adjusted for PMA at scan | 1,256 (291) | +0.32 [+0.20, +0.45] | <.001 |
| *Imaging-related factors* |  |  |  |
| Scanner fixed effects | 1,256 (291) | +0.32 [+0.19, +0.44] | <.001 |
| Site fixed effects | 1,256 (291) | +0.32 [+0.19, +0.44] | <.001 |
| No harmonization, scanner fixed effects | 1,256 (291) | +0.31 [+0.19, +0.43] | <.001 |
| Leaving out one scanner at a time (24 scanners) | 1,154-1,235 (266-288) | +0.30 to +0.34 | <.001 |
| Image quality as a smooth term | 1,256 (291) | +0.32 [+0.19, +0.44] | <.001 |
| Highest-quality half of scans | 670 (176) | +0.29 [+0.12, +0.46] | .001 |
| Total brain volume | 1,217 (285) | +0.34 [+0.22, +0.46] | <.001 |
| *Perinatal factors* |  |  |  |
| Birth weight for gestational age | 1,235 (289) | +0.32 [+0.20, +0.45] | <.001 |
| Fetal growth restriction | 1,256 (291) | +0.32 [+0.20, +0.45] | <.001 |
| NICU admission | 1,237 (288) | +0.31 [+0.18, +0.43] | <.001 |
| All perinatal factors and brain volume | 1,186 (280) | +0.31 [+0.18, +0.44] | <.001 |
| Excluding NICU admission or growth restriction | 1,028 (196) | +0.30 [+0.15, +0.45] | <.001 |
| Excluding births < 32 weeks | 1,244 (284) | +0.31 [+0.19, +0.44] | <.001 |
| Excluding births < 37 weeks | 1,154 (234) | +0.23 [+0.10, +0.37] | <.001 |
| Excluding multiple gestations | 1,244 (287) | +0.32 [+0.19, +0.44] | <.001 |
| Labor onset (spontaneous, induced, no labor) | 1,236 (291) | +0.31 [+0.18, +0.44] | <.001 |
| HDP × labor onset | 1,236 (291) | — | .07 |
| Spontaneous labor | 485 (51) | +0.32 [+0.06, +0.58] | .016 |
| Induced labor | 605 (193) | +0.22 [+0.05, +0.39] | .010 |
| No labor | 146 (47) | +0.65 [+0.33, +0.97] | <.001 |
| *Co-occurring pregnancy complications* |  |  |  |
| Adjusted for co-occurring complications | 1,256 (291) | +0.31 [+0.19, +0.44] | <.001 |
| Excluding co-occurring complications | 995 (204) | +0.32 [+0.17, +0.47] | <.001 |
| *Maternal health and substance use* |  |  |  |
| Any prenatal substance use | 1,252 (290) | +0.32 [+0.20, +0.44] | <.001 |
| Nicotine, alcohol, cannabis, and opioid use | 1,252 (290) | +0.31 [+0.18, +0.43] | <.001 |
| Excluding any prenatal substance use | 560 (119) | +0.38 [+0.20, +0.55] | <.001 |
| Pre-pregnancy body mass index | 1,214 (283) | +0.28 [+0.15, +0.41] | <.001 |
| Nulliparity | 1,221 (283) | +0.35 [+0.22, +0.48] | <.001 |
| Diabetes (pre-existing or gestational) | 1,256 (291) | +0.31 [+0.18, +0.43] | <.001 |
| Low-dose aspirin | 555 (124) | +0.51 [+0.30, +0.71] | <.001 |
| *Sociodemographic factors* |  |  |  |
| Maternal age and race and ethnicity | 1,256 (291) | +0.31 [+0.19, +0.44] | <.001 |
| + Maternal education | 1,251 (290) | +0.31 [+0.18, +0.44] | <.001 |
| + Household income | 1,196 (273) | +0.26 [+0.13, +0.39] | <.001 |
| *Combined adjustment* |  |  |  |
| All sociodemographic, perinatal, maternal health, and substance-use factors, labor onset, cesarean delivery, and brain volume | 1,066 (250) | +0.23 [+0.08, +0.38] | .003 |
| *Effect modification* |  |  |  |
| HDP × infant sex | 1,256 (291) | −0.09 [−0.34, +0.16] | .49 |
| *Clinical presentation (within HDP)* |  |  |  |
| Preeclampsia or eclampsia vs gestational hypertension | 291 (133) | +0.15 [−0.08, +0.37] | .20 |
| With vs without history of hypertension | 291 (117) | +0.08 [−0.14, +0.31] | .47 |
| With vs without antihypertensive medication | 291 (59) | −0.11 [−0.39, +0.17] | .43 |

*Note.* β values are standardized differences in global cortical thickness between the HDP and normotensive groups adjusted for postmenstrual age at scan (positive = thicker in HDP), from the primary model with the listed modification. The leave-one-scanner-out row gives the range of sample sizes and estimates across the 24 models. Within-HDP rows compare HDP subgroups (n = HDP infants; second number = infants in the first-named subgroup). The combined-adjustment model was restricted to infants with complete data on all covariates. The HDP × infant sex row gives the interaction coefficient, and the HDP × labor onset row gives the p value of the 2-df interaction test. HDP = hypertensive disorders of pregnancy; NICU = neonatal intensive care unit.

### Greater cortical thickness extended across HDP presentations

Within the HDP group, cortical thickness did not differ between infants of mothers with preeclampsia or eclampsia and those of mothers with gestational hypertension, between infants of mothers with and without a history of hypertension, or between infants of mothers who did and did not report taking antihypertensive medication (Table 4).

#### Greater cortical thickness was concentrated in motor, attention, and frontal regions

To examine the regional distribution of differences in thickness across the cortex, we fit the primary cortical-thickness model separately to each of 280 cortical parcels from the Myers-Labonté neonatal cortical atlas,^35^ applying FDR correction across parcels. The HDP group had greater cortical thickness in 100 of 280 parcels after FDR correction, and no parcel had significantly thinner cortex (Figure 4a). The largest proportions of parcels with significant differences were in inferior and superior motor, dorsal attention, lateral orbitofrontal, and anterior default networks, and the smallest were in visual networks (Figure 4b). Notably, these parcel-level differences were essentially unrelated to parcel-level associations with image quality (Spearman ρ = −.01) and to scanner-related variance (ρ = .07).

**Figure 4.**
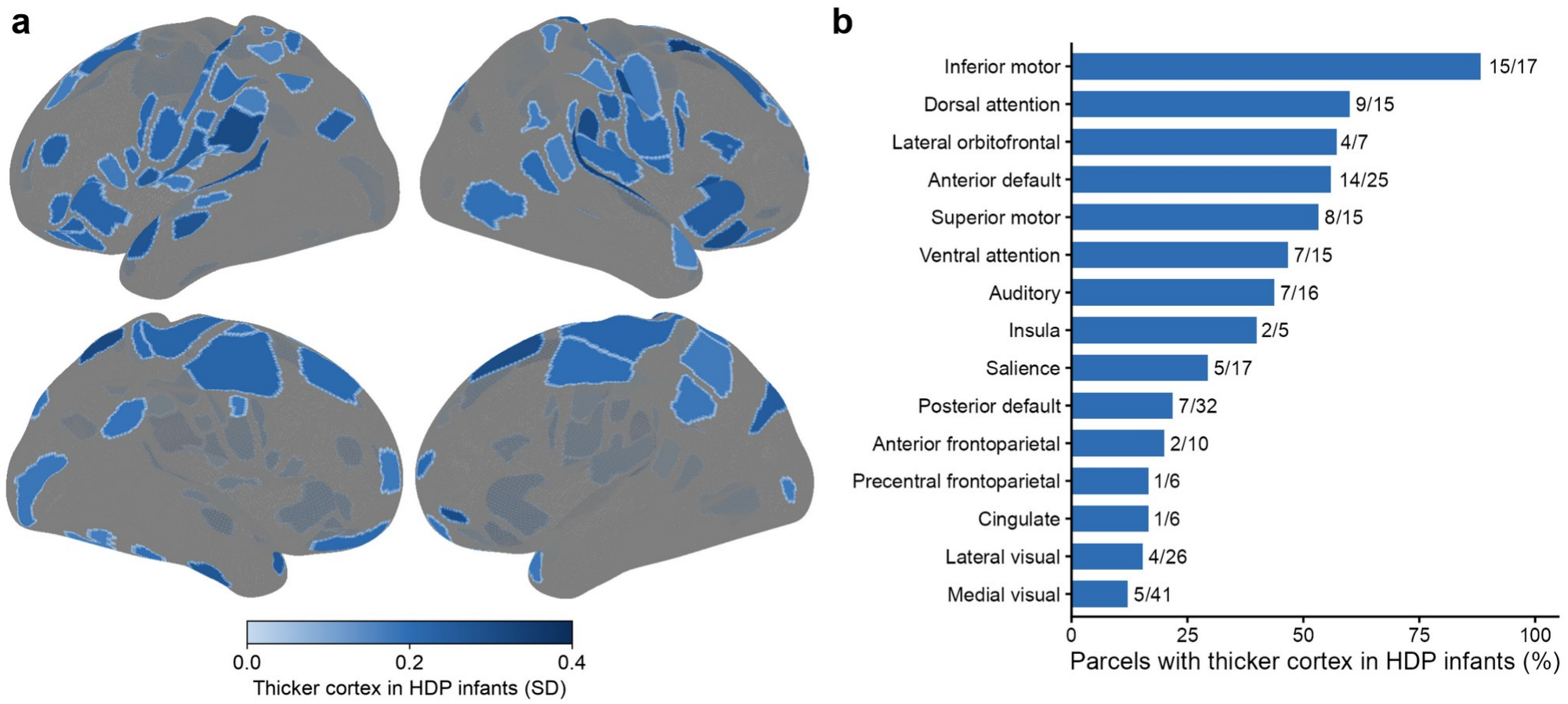
Regional distribution of greater cortical thickness following HDP. *Note.* (a) Cortical parcels from the Myers-Labonté neonatal cortical atlas with greater thickness in the HDP group after false discovery rate (FDR) correction, shown on lateral (top) and medial (bottom) views of the left and right hemispheres. Color indicates the size of the difference in standard deviation units; gray parcels did not differ. (b) Percentage of parcels within each network showing greater thickness in the HDP group, with counts of significant and total parcels. Networks with fewer than five parcels are not shown. HDP = hypertensive disorders of pregnancy.

## Discussion

This study is the first large multimodal characterization of infant brain development following hypertensive disorders of pregnancy (HDP). We found that infants born following HDP had greater cortical thickness than did infants born following normotensive pregnancies when compared at the same postmenstrual age (PMA). This difference was present in more than one-third of cortical parcels, concentrated in motor, attention, and frontal regions, and remained robust after accounting for a comprehensive range of sociodemographic, maternal, perinatal, and imaging-related factors. In contrast, hypertensive pregnancy was not consistently associated with absolute sulcal depth, white-matter microstructure, or functional-network organization. Together, these findings identify an early, regionally concentrated difference in cortical thickness following HDP and show that delivery timing contributes substantially to, but does not fully account for, the association between HDP and infant cortical thickness.

Greater cortical thickness following hypertensive pregnancy is particularly notable during infancy, when the cortex is undergoing rapid structural reorganization that may shape later cognitive and behavioral development. Cortical thickness increases rapidly from birth, reaches a whole-brain peak at approximately 12 to 14 months, and then begins to decrease, although the timing of these changes varies substantially across regions.^14,36,37^ At this age, MRI-derived cortical thickness reflects multiple overlapping processes, including dendritic arborization, synaptogenesis, glial development, and intracortical myelination, rather than a single aspect of maturation.^14,37^ Thus, the greater cortical thickness documented here following HDP at approximately 43 weeks PMA, near the beginning of this period of cortical growth, may reflect infants born following HDP beginning this period with thicker cortex or more rapidly thickening cortex in these infants during their first postnatal weeks. Individual differences in early cortical trajectories, particularly in frontal regions, have been associated with cognitive function later in childhood.^14^ Therefore, the greater cortical thickness observed following HDP may represent one of the earliest measurable indications that cortical development is beginning to follow a distinct trajectory, with implications extending beyond infancy.

The regional distribution of greater cortical thickness also helps clarify why this finding may matter. Differences were concentrated in motor, dorsal-attention, lateral orbitofrontal, and anterior default-network regions and were least evident in visual regions. These systems support motor control, attention, and higher-order cognition, domains in which children born following HDP are at elevated risk for later difficulties.^2–4^ The concentration of differences in frontal regions parallels findings in early adolescence, when offspring of mothers with hypertension during pregnancy have been found to have greater cortical thickness in regions including lateral orbitofrontal cortex that persisted from 9-10 to 11-12 years of age, along with more internalizing and externalizing problems.^6^ The present findings suggest that such differences are already detectable in infancy, well before the neurodevelopmental and psychiatric outcomes associated with HDP typically emerge.

Delivery timing was an integral component of the group difference in cortical thickness. Infants born following hypertensive pregnancy were delivered, on average, 1.3 weeks earlier than were infants born following normotensive pregnancies and, at the same PMA, had therefore spent more of the corresponding developmental period outside the uterus. Across the full sample, lower gestational age at birth was associated with greater cortical thickness, including beyond the conventional threshold for preterm birth. This pattern is consistent with greater cortical thickness at term-equivalent age in infants born very preterm,^29^ and extends it to infants born at term, as those born at 37-38 weeks had greater cortical thickness than did those born at 39 weeks or later. Earlier delivery is a common and evidence-based component of HDP management, making its contribution clinically meaningful rather than incidental to HDP .^23–25^

Earlier delivery did not, however, account fully for the group difference in cortical thickness. Greater cortical thickness following hypertensive pregnancy was attenuated but remained after accounting for gestational age at birth and among infants born at 39 weeks or later. Therefore, changes in the intrauterine environment associated with HDP may contribute alongside delivery timing. Placental dysfunction may impair oxygen and nutrient exchange and generate angiogenic imbalance, oxidative stress, and inflammatory signaling, processes that have been found to influence cerebral vascular development, glial maturation, dendritic growth, and synapse formation in the developing cortex.^38,39^ Studies combining infant MRI with placental pathology and maternal or neonatal biomarkers will be important for identifying which of these processes contribute to greater cortical thickness following HDP.

Findings from the other imaging modalities in this study sharpen the interpretation of the group difference in cortical thickness. White-matter microstructure and absolute sulcal depth varied with gestational age at birth but did not differ consistently between infants born following HDP and normotensive pregnancies at the same PMA. Previous reports of white-matter differences following HDP have primarily involved infants born very preterm or recruited from neonatal intensive care settings, suggesting that these differences are most evident in more premature or clinically affected populations.^19,20^ Functional-network modularity and participation coefficient were not associated with either HDP or gestational age at birth. Infant resting-state functional MRI is particularly sensitive to motion, sleep state, and changing neurovascular physiology, and the functional analyses included a smaller sample and global measures of network organization.^40^ Therefore, more localized or later-emerging differences in connectivity are possible. Nevertheless, the multimodal findings demonstrate that HDP was not associated with a generalized difference across infant brain systems. Rather, greater cortical thickness emerged as the clearest and most consistent difference following HDP.

The scale, developmental design, and imaging depth of HBCD strengthen these conclusions. This multisite cohort included substantially more infants born following HDP than previous infant imaging studies, sampled births across the gestational-age range, and scanned infants within a narrow PMA window. Rather than relying on radiologist-rated abnormalities, regional volumes, or a single imaging modality, we quantified complementary features of white-matter microstructure, cortical thickness and folding, and functional-network segregation and integration. Harmonized high-resolution acquisition, infant-specific processing pipelines, and rigorous image-quality assessment further allowed these measures to be examined across scanners and sites. This breadth was critical for establishing that greater cortical thickness, rather than a generalized difference across brain systems, most clearly characterized the infant brain following HDP.

This study has several limitations. First, HDP was classified from maternal report rather than obstetric records, which may have introduced exposure misclassification and prevented us from determining its timing, severity, blood-pressure course, treatment, and indication for delivery. Second, the observational design precludes causal conclusions about the contribution of delivery timing and cannot eliminate residual confounding by unmeasured maternal, placental, or neonatal characteristics.

Third, it is challenging to measure cortical thickness in neonates because incomplete myelination reduces tissue contrast, and thickness estimates depend on accurate placement of the gray-white matter and pial boundaries.^37,41^ HBCD used infant-specific T2-weighted surface reconstruction and manual quality review. In addition, the cortical-thickness difference was similar after adjustment for image quality, among the higher-quality half of scans, and across scanners, and its regional pattern was unrelated to image quality. These findings argue against a measurement artifact, although they cannot eliminate segmentation error or establish the cellular basis of MRI-derived cortical thickness. Finally, imaging was conducted at a single timepoint, so the subsequent course of the group difference in cortical thickness is unknown.

In conclusion, this large multimodal study identified a difference in cortical thickness following hypertensive pregnancy that was already evident within weeks of the expected date of delivery. Earlier delivery accounted for part, but not all, of this difference, demonstrating that delivery timing is essential to understanding how HDP is related to the infant brain. Rather than producing a generalized difference across brain systems, HDP was most consistently associated with cortical thickness. Longitudinal HBCD assessments will elucidate how this early cortical difference develops and whether it contributes to the elevated neurodevelopmental and psychiatric risk later observed in children born following HDP.

## Methods

### Measures

#### Maternal demographics

At Visit 1, mothers self-reported their highest level of education, total household income before taxes over the past 12 months, and race and ethnicity. Mothers identifying as Hispanic or Latino, alone or with another group, were classified as Hispanic or Latino; all others were classified by race. Maternal age at delivery and recruitment site were obtained from administrative records collected by HBCD staff during screening.

#### Infant demographics

Infant sex and gestational age at birth were also obtained from these administrative records. Gestational age at birth was calculated as completed weeks from the first day of the mothers last menstrual period to birth, and preterm birth was defined as delivery before 37 weeks’ gestation.^42^ Postnatal age at scan (time from birth to MRI) was calculated from the imaging metadata. Postmenstrual age at scan (PMA) was gestational age at birth plus postnatal age at scan. HBCD scheduled the Visit 2 MRI by PMA, which we use as age at scan, given prior evidence that adjusting for postnatal age rather than PMA conflates gestational age at birth with general brain maturation.^34^

#### Hypertensive disorders of pregnancy

At Visit 1, mothers reported on a chronic conditions questionnaire whether they had ever been told that they had hypertension. Hypertensive disorders of pregnancy (HDP) were assessed retrospectively at Visit 2 using a pregnancy and infant health questionnaire. Mothers were asked, “During your pregnancy, were you ever told that you had any of the following?” and selected applicable conditions from a list of 11 pregnancy complications. HDP was defined as endorsement of either “High blood pressure (hypertension) that was first diagnosed during the pregnancy” or “Pre-eclampsia or eclampsia (high blood pressure related to pregnancy).” Infants of mothers who reported HDP formed the HDP group, regardless of a history of hypertension, and infants of mothers who reported neither HDP nor a history of hypertension formed the normotensive group. Mothers in both groups could report other pregnancy complications.

#### Perinatal characteristics

Co-occurring pregnancy complications were defined as endorsement of any of the nine remaining non-hypertensive pregnancy complications. Fetal growth restriction, reported as “fetal growth restriction or poor growth of the baby,” was also examined separately. At Visit 2, mothers additionally reported their infant’s birth weight in pounds and ounces and whether the infant had been admitted to a neonatal intensive care unit (NICU). Birth weight for gestational age was calculated as a sex-specific z score, estimated within the present sample from a smooth function of gestational age at birth. Birth weights below 400 g or above 6,000 g were treated as missing.

#### Maternal health and substance use

At Visit 1, mothers reported pre-pregnancy height and weight, used to calculate pre-pregnancy body mass index (BMI); the number of previous pregnancies and live births, used to classify parity; and any diagnosis of type 1 or type 2 diabetes. BMI values below 13 or above 70 were treated as missing.

Mothers also reported low-dose aspirin use to prevent preeclampsia at Visit 1. At Visit 2, mothers reported gestational diabetes, labor onset (spontaneous, induced, or no labor), and mode of delivery, and multiple gestation was identified from the reported reasons for cesarean delivery. Antihypertensive use was defined as any antihypertensive agent (e.g., labetalol, nifedipine, methyldopa, hydralazine) among RxNorm-coded medications reported at Visits 1 and 2. Prenatal nicotine, alcohol, cannabis, and opioid use were assessed at Visits 1 and 2 with the Timeline Followback, a calendar-based interview of weekly substance use,^43^ and each was coded as any versus no reported use across sampled prenatal periods. Measures with no responses were treated as missing, and any substance use as absent only when nonuse of all four substances was reported.

### Infant MRI

#### MRI Overview

Infant MRI data were acquired at Visit 2 during natural sleep at 27 HBCD recruitment sites using harmonized protocols across three 3T scanner vendors: GE, Philips, and Siemens.^44^ Scanner models included the GE MR750; Philips Achieva, MR7700, and R2D2; and Siemens Prisma and Prisma Fit.

### Diffusion MRI

The HBCD diffusion MRI protocol acquired approximately 140 diffusion-weighted echo-planar images at 1.7-mm isotropic resolution over approximately 12.5 minutes.

Multi-shell diffusion encoding included four nonzero diffusion-weighting levels (b = 500, 1,000, 2,000, and 3,000 s/mm²), with interspersed b = 0 images and reversed anterior-to-posterior and posterior-to-anterior phase encoding.^44^

Diffusion-weighted images were processed centrally by the HBCD Study dMRI working group using QSIPrep version 1.0.1.dev0+gee9aa2e.d20250115 and QSIRecon version 1.0.1.dev0+gf78c888.d20250114.^45,46^ Preprocessing included denoising, motion and distortion correction, co-registration, spatial normalization, and tissue segmentation.

We examined three complementary measures of white-matter microstructure: fractional anisotropy (FA), mean diffusivity (MD), and mean kurtosis tensor (MKT). FA measures the extent to which water diffuses preferentially along one direction, whereas MD measures the average magnitude of diffusion across directions.^47^ MKT is estimated using the diffusion kurtosis model, which captures non-Gaussian diffusion that arises as water interacts with cell membranes, myelin, and other tissue structures,^48,49^ and has been found to be a sensitive measure of developmental differences in white-matter microstructure.^50^ All three measures were obtained from the DIPY diffusion kurtosis workflow implemented in QSIRecon,^51,52^ with FA derived from the diffusion-tensor fit and MD and MKT derived from the kurtosis fit.

We derived global cerebral white-matter measures using participant-specific anatomical masks. For each infant, the left and right cerebral white-matter regions from the QSIPrep SynthSeg segmentation were combined into a single mask and applied to the FA, MD, and MKT maps. The median of nonzero, finite voxels yielded one global value per measure for each infant. Of 1,595 infants with matched diffusion maps and segmentations, two were excluded for missing a hemisphere. After requiring complete exposure and model-covariate data, 1,436 infants (344 in the HDP group and 1,092 in the normotensive group) were eligible before harmonization.

For secondary bundle-level analyses, we used the median FA, MD, and MKT within each white-matter bundle reconstructed by DSI Studio in QSIRecon. Bundles reconstructed in fewer than 80% of infants were excluded, leaving 63 bundles.

Diffusion-image quality was indexed by the neighboring diffusion-weighted image correlation, as recommended in the HBCD Data Release Docs, and was included as a continuous image-quality covariate.

### Structural MRI

The HBCD structural MRI protocol acquired T1- and T2-weighted images at 0.8-mm isotropic resolution using acquisition parameters harmonized across scanner manufacturers^44,53,54^ with embedded navigators for motion tracking.^55–57^ T2-weighted images were emphasized because incomplete myelination in infancy reduces gray-white matter contrast on T1-weighted images.^35,54^

Structural images were processed centrally by the HBCD Study using BIBSNet version 3.6.0^58^ and NiBabies version 25.2.0.^59^ At Visit 2, the neonatal M-CRIB-S workflow used T2-weighted images to reconstruct the cortical surfaces.^60^

We examined two measures of cortical morphology: cortical thickness, which indexes the distance between the white-matter and pial surfaces,^61^ and sulcal depth, which characterizes cortical folding.^13^

Global cortical thickness and absolute sulcal depth were averaged across both hemispheres, weighting each vertex by its midthickness-surface vertex area in fsLR space. Absolute values were used so that signed depths would not cancel when averaged across the cortex. After requiring complete exposure and model-covariate data, 1,292 infants (302 in the HDP group and 990 in the normotensive group) were eligible before harmonization.

For secondary parcel-level analyses, cortical thickness and signed sulcal depth were summarized within each parcel of the Myers-Labonté neonatal cortical atlas.^35^

Parcels represented in fewer than 80% of infants were excluded, leaving 280 parcels. Total brain volume, used in sensitivity analyses, was calculated by summing cerebral, cerebellar, subcortical, and brainstem tissue labels from the BIBSNet T2-weighted segmentation, excluding ventricles and cerebrospinal fluid. Structural-image quality was indexed by the session-specific BrainSwipes summary score, the proportion of favorable manual reviews of cortical-surface placement and anatomical registration and was included as a continuous image-quality covariate.

### Resting-state functional MRI

Resting-state functional MRI data were acquired using at least two runs of 7.5 minutes each at 2-mm isotropic resolution, with a repetition time of 1,725 ms and a multiband factor of 4. Head motion was monitored during acquisition using FIRMM, with additional runs collected when possible. Forward and reverse phase-encoding spin-echo images were acquired for distortion correction.^44,62^

Functional images were processed centrally by the HBCD Study using NiBabies version 25.2.0 and XCP-D version 0.12.0 with --mode HBCD. XCP-D removed the first four volumes, regressed 36 motion and physiological nuisance terms, despiked and temporally filtered the data between 0.01 and 0.08 Hz, and censored volumes with framewise displacement greater than 0.30 mm.

We examined two measures of whole-brain functional-network organization: network modularity and mean participation coefficient. Modularity measures the extent to which brain regions form distinct communities, with greater modularity indexing stronger connectivity within communities and weaker connectivity between them.^63^ The participation coefficient measures how evenly each cortical region connects across predefined functional systems.^64^

Postprocessed runs were concatenated within each session. Regional time series were extracted using the Myers-Labonté neonatal cortical atlas,^35^ and functional connectivity between each pair of regions was calculated as the Pearson correlation between their time series. Three parcels represented in fewer than 80% of infants and four parcels without a functional-system assignment were excluded. Network modularity and mean participation coefficient were then computed from each infant’s signed, weighted connectivity matrix across the remaining 276 parcels, using the predefined Myers-Labonté functional systems as the network partition. Modularity combined the positive and negative weights,^64^ and the participation coefficient was averaged over positive and negative weights. Both metrics were computed using Python scripts from Tooley et al.^65^. Functional analyses required a complete connectivity matrix, at least 5.0 minutes of data after motion censoring, and complete exposure and model-covariate data, yielding 1,011 infants (225 in the HDP group and 786 in the normotensive group) eligible before harmonization. Mean framewise displacement after censoring and the duration of retained low-motion data were included as continuous image-quality covariates.

## Data analysis

Imaging measures were derived using Python version 3.12, and statistical analyses were conducted in R version 4.5.2. Analyses included participants with complete data for all variables in each model; missing values were not imputed. Statistical significance was defined as p < .05 or false discovery rate (FDR)-adjusted q < .05, as applicable.

### Scanner harmonization

Given documented residual scanner-related variation in HBCD imaging measures despite harmonized acquisition,^66^ we harmonized imaging measures across scanners before analysis using CovBat-GAM implemented in the ComBatFamily R package (version 0.2.2).^67,68^ Each unique combination of scanner and software version was treated as a separate batch. Infants scanned on more than one scanner during the session and batches containing fewer than 10 infants were excluded, leaving 28 diffusion, 24 structural, and 24 functional MRI batches. Global measures were harmonized jointly within each modality, and the empirical Bayes step was omitted given the small number of measures per modality. The harmonization model preserved variation associated with HDP, infant sex, and a smooth function of postmenstrual age at scan. Each analysis with additional covariates or a restricted sample was re-harmonized within that sample with those covariates preserved. Image-quality covariates were not included in the harmonization models, as they are systematically related to scanner, but were included in all analysis models.

### Primary analyses

First, we used separate generalized additive models (GAMs) to compare infants in the HDP and normotensive groups on each of the seven global infant brain measures: MD, FA, MKT, cortical thickness, absolute sulcal depth, network modularity, and mean participation coefficient. Each harmonized outcome was standardized, so the HDP coefficient represents the adjusted group difference in standard deviations. All primary models adjusted for infant sex and modeled postmenstrual age (PMA) at scan as a penalized thin-plate regression spline, allowing its association with each outcome to be nonlinear. Gestational age at birth was not included, so the primary models estimate the total association between HDP and each outcome. Models also included the modality-specific image-quality covariates described above. Models were estimated by restricted maximum likelihood in the mgcv R package (version 1.9.3)^69^ with heteroskedasticity-robust (sandwich) standard errors. FDR correction was applied across the seven global HDP tests, and we report both unadjusted p values and FDR-adjusted q values. We calculated the minimum detectable effect for each measure as 2.8 times its robust standard error, corresponding to 80% power at a two-sided α of .05.

Second, we examined the contribution of delivery timing. We first modeled gestational age at birth as a penalized thin-plate regression spline adjusted for HDP, infant sex, image quality, and PMA at scan. Associations of gestational age at birth with each outcome were evaluated using approximate Wald tests of the smooth term, with FDR correction across the seven outcomes. To test whether these associations differed by group, we added a smooth difference term for the HDP group, tested in the same way. As few HDP infants were born at the extremes of gestational age, interaction tests were restricted to infants born at 35-40 weeks (approximately 90% of the sample). We then added gestational age at birth to each primary model as a penalized thin-plate regression spline, using harmonized data that preserved gestational-age-related variation.^70^ The change in the HDP coefficient from the primary model indexes the portion of the association accounted for by delivery timing. We estimated 95% confidence intervals for this change, and for the proportion of the total difference it represented, from 10,000 bootstrap resamples of infants drawn within scanner batch, re-harmonizing the data and refitting both models in each resample, with both coefficients expressed in standard deviations of the primary harmonized outcome. FDR correction was applied across the seven HDP tests from these models. Finally, among infants born at 37 weeks or later, we compared cortical thickness between those born at 37 to 38 weeks and at 39 weeks or later, adjusting for HDP, using data re-harmonized within this subset with gestational age at birth entered linearly. We also repeated the primary cortical-thickness model among infants born at 39 weeks or later, for whom delivery timing was similar across groups, using data re-harmonized within this subset. *Secondary analyses*

#### Sociodemographic factors

We repeated the primary model additionally adjusting for maternal age and race and ethnicity and then fit separate models also adjusting for maternal education or household income. Education, household income, and race and ethnicity were entered as categorical variables, and maternal age at delivery as a continuous variable.

#### Perinatal factors

We first adjusted for the presence of any other reported pregnancy complication and then excluded infants in either group whose mothers reported a pregnancy complication other than HDP. We also repeated the primary model with additional adjustment for birth weight for gestational age, fetal growth restriction, and NICU admission, separately and together, and after excluding infants admitted to the NICU or with fetal growth restriction. We then separately excluded infants born before 32 weeks and those born before 37 weeks. We also excluded twins and other multiple births and, in a separate model, adjusted for labor onset (spontaneous labor, induced labor, or no labor [planned cesarean delivery]). Variation in the group difference by labor onset was tested by adding HDP × labor onset terms and using a likelihood-ratio test. We also estimated the group difference within each labor-onset category from the interaction model.

#### Maternal health and substance use

We repeated the primary model with adjustment for any prenatal substance use, for nicotine, alcohol, cannabis, and opioid use entered separately, for pre-pregnancy BMI, nulliparity, diabetes, and low-dose aspirin use, each in a separate model, and after excluding infants of mothers who reported any prenatal substance use.

#### Imaging-related factors

We repeated the primary model with additional adjustment for total brain volume. We also added scanner or site fixed effects, analyzed unharmonized data with scanner fixed effects, modeled image quality as a smooth term, and restricted analyses to the higher-quality half of scans. We also repeated the primary model leaving out each scanner in turn and tested for an HDP-by-scanner interaction using a likelihood-ratio test.

#### Combined adjustment and effect modification

We fit a single model adjusting for all sociodemographic, perinatal, maternal health, and substance-use covariates, labor onset, cesarean delivery, and total brain volume, restricted to infants with complete data. Low-dose aspirin was not included because it was available for fewer than half of infants. To test whether the group difference varied by infant sex, we added an HDP × infant sex interaction to the primary model.

### Differences across clinical presentations of HDP

We compared infants within the HDP group (1) between pregnancies with gestational hypertension and those with preeclampsia or eclampsia; (2) between pregnancies with versus without a reported general history of hypertension; and (3) between pregnancies with versus without reported antihypertensive medication.

#### Regional distribution

We fit the primary cortical-thickness model separately to each of 280 cortical parcels with adequate coverage. Parcel measures were also harmonized using CovBat-GAM; given the larger number of measures, we included the empirical Bayes step. Missing parcel values were filled with the batch median for harmonization only and restored as missing before analysis. FDR correction was applied across parcels. To assess whether the regional pattern reflected image quality or scanner-related variation, we computed Spearman correlations between parcel-level standardized group differences and parcel-level associations with image quality and with the proportion of parcel variance attributable to scanner before harmonization. These correlations are reported descriptively, as parcels are spatially dependent and estimated in the same infants.

## Acknowledgements

Data used in the preparation of this article were obtained from the HEALthy Brain and Child Development (HBCD) Study (https://hbcdstudy.org/), held in the NIH Brain Development Cohorts Data Sharing Platform. This is a multisite, longitudinal study designed to recruit approximately 7,000 families and follow them from pregnancy to early childhood. A full list of participating sites is available at: https://hbcdstudy.org/recruitment-sites/. HBCD Study Consortium investigators designed and implemented the study and/or provided data but did not necessarily participate in the analysis or writing of this report. This manuscript reflects the views of the authors and may not reflect the opinions or views of the NIH or the HBCD Study Consortium investigators. The HBCD Study is supported by the NIH and additional federal partners under award numbers U01DA055352, U01DA055353, U01DA055366, U01DA055365, U01DA055362, U01DA055342, U01DA055360, U01DA055350, U01DA055338, U01DA055355, U01DA055363, U01DA055349, U01DA055361, U01DA055316, U01DA055344, U01DA055322, U01DA055369, U01DA055358, U01DA055371, U01DA055359, U01DA055354, U01DA055370, U01DA055347, U01DA055357, U01DA055367, U24DA055325, and U24DA055330. A full list of supporters is available at https://hbcdstudy.org/federal-partners/. The HBCD data repository grows and changes over time. The data used in this report came from Release 2.1 (https://doi.org/10.82525/zk84-vc08). Data analysis and preparation of this manuscript were supported by the National Institute of Mental Health (R37MH101495 and R01MH140425 to IHG; F31MH146295 to CA), the National Science Foundation Graduate Research Fellowship Program (to EG and JAR), the Stanford Interdisciplinary Graduate Fellowship (to CA), the Stanford University Knight-Hennessy Scholars Program (to JAR), the National Academies of Sciences, Engineering, and Medicine’s Ford Foundation Predoctoral Fellowship (to JAR), the Institute of International Education Quad Fellowship (to JAR), and the Wu Tsai Neurosciences Institute (to EG, GG, CA, and JAR).

## Data availability

Data used in this study are available from the HEALthy Brain and Child Development (HBCD) Study, Release 2.1 (https://doi.org/10.82525/zk84-vc08), through the NIH Brain Development Cohorts Data Sharing Platform to investigators with an approved Data Use Certification. Participant-level data cannot be shared by the authors.

## Ethics approval and consent to participate

All HBCD procedures were approved by the University of California San Diego single Institutional Review Board. Adult participants provided written informed consent and parental permission for their child. This analysis used de-identified HBCD Release 2.1 data.

## Competing interests

The authors declare no competing interests.

## Code availability

Analysis code and documentation are available on GitHub (https://github.com/eugiampetruzzi/hbcd_hdp_infant_brain). Code was first developed by the corresponding author (EG) with the assistance of AI coding tools (Codex, OpenAI, GPT 5.6; Claude Code, Anthropic, Opus 5.5) and then independently reviewed and revised by a second author (RP).

## Notes

### Competing Interest Statement

The authors have declared no competing interest.

### Author Declarations

The Institutional Review Board of the University of California San Diego gave ethical approval for the HBCD Study from which the de-identified data used in this work were obtained.

